# Stakeholder Priorities for Integrating FemTech and Patient-Generated Health Data into Women’s Healthcare in Ireland: A Delphi Study

**DOI:** 10.64898/2026.12.10.26370154

**Authors:** Jennifer Cooney-Quane, Debra Daly, Sarah Foley

## Abstract

**Objective:** The objective of this study was to bring together a diverse range of stakeholders to identify and establish consensus on key priorities for integrating FemTech and patient-generated health data (PGHD) into clinical care in Ireland.

**Materials and Methods:** Through a structured, three-stage online Delphi study, stakeholders with expertise in women’s health, digital health, or the use of PGHD, identified, rated, and ranked priorities related to the incorporation of FemTech and patient-generated health data into clinical care in Ireland. Qualitative and quantitative methods were used to analyse the data.

**Results:** Twenty-two priorities were identified in round 1, of which 21 met the consensus criteria for inclusion by round 3. Borda ranking identified the top ten priorities. These ten priorities broadly reflected four key areas for action: 1. increased healthcare professional education, training, and clinical guidelines; 2. timely access to healthcare, women’s health education, and increased supports for patients/the public; 3. FemTech which is co-designed with patients, clinically validated, and is comprehensive and customisable; 4. increased funding for women’s health research.

**Conclusions:** These findings may inform the prioritisation of future research, FemTech development, and policy with the potential for supporting PGHD integration into women’s healthcare in the future.

**Short Condensation:** Stakeholder-identified priorities for incorporating FemTech and PGHD into clinical care in Ireland encompass improvements in healthcare provider women’s health education, healthcare access, evidence-based FemTech, and women’s health research.

## Introduction

FemTech is a rapidly growing field encompassing digital health technologies, including mobile health applications (apps), wearable devices, and other technologies. Associated primarily with menstrual and reproductive health (for example, period, fertility and pregnancy tracking apps), FemTech’s scope has broadened to include health conditions which may be influenced by, or fluctuate across the menstrual cycle or menopause transition, or which are unique to, or disproportionately affect women (1). Uptake of these technologies has grown over the last number of years, with smartphones and wearable devices linked to digital health apps increasingly being used to track various aspects of reproductive health and well-being (2).

Patient-generated health data (PGHD), collected via these technologies, has the potential to enhance patients’ understanding of their symptoms and reproductive health experiences. PGHD can reinforce the legitimacy of symptoms and experiences which can be subjective or difficult to quantify; support monitoring of disease fluctuations, triggers, progression, and responses to treatment; support patient-doctor communication, diagnosis, and disease management; in addition to supporting medical research (1, 3–5).

FemTech has emerged against a backdrop of challenges in women’s healthcare, including diagnostic delays, and experiences of symptom normalisation and dismissal (6, 7), in a wider context whereby women’s health^a^ research has been under-prioritised and under-funded, and significant gaps in sex- and gender-based topics exist in medical education. These wider challenges are exemplified by endometriosis, a chronic, systemic inflammatory condition characterised by the presence of endometrial-like tissue outside of the uterus, affecting around 1 in 10 women of reproductive age, and for which average diagnostic delays of 6 to 10 years have been observed (3, 6). Heterogeneous symptom presentations, poor understanding of aetiology, limited healthcare professional (HCP) awareness, and the normalisation and dismissal of symptoms can present challenges for diagnosis (3, 6). FemTech and PGHD can support endometriosis care, offering opportunities to document symptom patterns, fluctuations and triggers, impact on quality of life and functioning, and response to treatment, and may improve the communication and legitimisation of these health experiences to HCPs, supporting clinical encounters (3, 8).

Despite this potential, the integration of PGHD into clinical care depends on a range of interrelated factors across patient, HCP, and healthcare system levels. Patient concerns included privacy and autonomy, data and technical reliability, tracking burden, patient health data literacy, and HCP data literacy (9). HCP concerns included data reliability, clinical time constraints, data relevance, HCP data literacy, data integration into patient electronic health records, clinical practice and clinical governance (4, 9). HCPs also had concerns around patient burden and impact on wellbeing, as well as patient data literacy (4, 9). Data security was a concern for both patients and HCPs (9).

In Ireland, the Digital for Care framework (2024-2030) outlines plans for a transition towards a more digitised and connected healthcare system, including electronic health records and digital health innovation (10). As such, establishing priorities to support meaningful integration of FemTech and PGHD into clinical care in Ireland is particularly timely. Although existing research has identified potential challenges to PGHD integration, there remains a need to establish which changes and supports stakeholders consider most important for addressing these challenges in the context of women’s health in Ireland.

**Thus, this study aimed to** bring together a diverse range of stakeholders to identify and establish consensus on key priorities for integrating FemTech and PGHD into clinical care in Ireland.

## Methods

### Study Design and Procedures

Using a three-stage online Delphi method, stakeholders identified, rated, and ranked priorities related to the incorporation of FemTech and patient-generated health data into clinical care in Ireland. The Delphi method is a structured, iterative, consensus-building process whereby experts are surveyed through multiple rounds, facilitating the development of consensus on a particular topic (11). The rounds are outlined below:

**Round 1**. stakeholders were asked “What are the most important changes or supports needed to ensure that patient-generated data can be effectively and appropriately integrated into clinical care?”, and “What are your reasons for selecting these changes or supports?”

**Round 2**. Stakeholders rated the list of priorities identified in round 1 on a scale of 1 to 9, where 1 = “Not important”, and 9 = “Very Important”.

**Round 3**. Stakeholders attended a webinar where the results of round 2 were presented, and a stakeholder roundtable discussion and small-group discussions were facilitated. Stakeholders re-rated all 22 priorities, including the four which did not meet the consensus threshold in round 2. Stakeholders were also asked to rank their top 10 priorities in order of importance. Re-rating and ranking were both carried out in round 3 to minimise participant burden and support stakeholder retention. An overview of the three-round Delphi design, including sample sizes, is presented in Figure 1.

**Figure 1.**
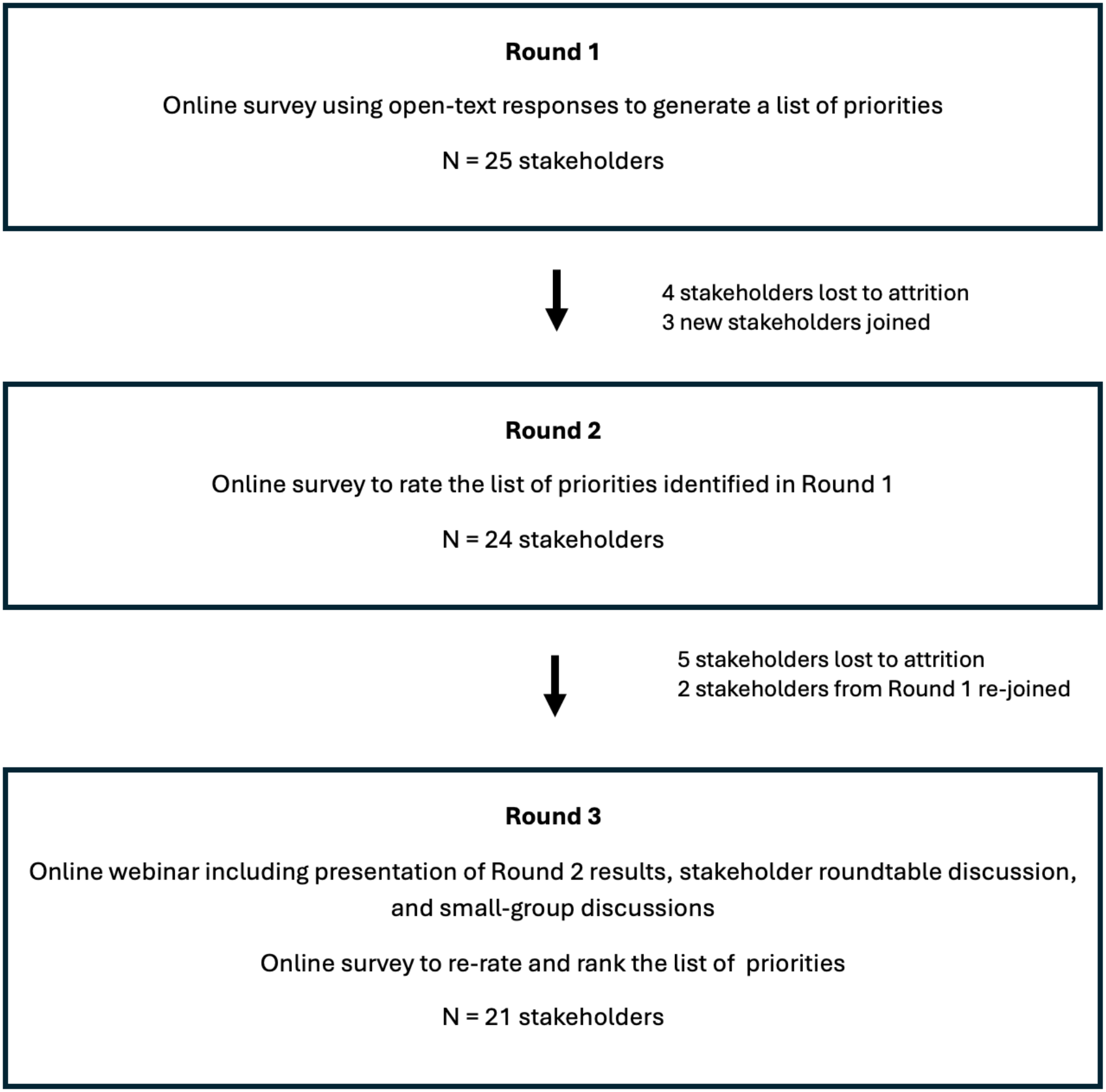
Overview of the Three-Round Delphi Design

### Stakeholders

Inclusion criteria: Individuals were eligible to take part if they were stakeholders with relevant expertise (including lived experience) related to women’s health, digital health, or the use of patient-generated data. This included individuals with lived experience of chronic illness and/or the menopause transition who were assigned female at birth and who had tracked theirsymptoms using FemTech (experts by lived experience), healthcare professionals working in women’s health, researchers in relevant fields, policymakers, patient advocates, and FemTech or health-technology developers. All stakeholder groups were based in Ireland, with the exception of developers who were recruited from across Europe. Stakeholders were required to be aged 18 or over, able to provide informed consent, and able to complete the Delphi in English.

Exclusion Criteria: Individuals were to be excluded if they did not have relevant professional expertise or lived experience in the topic area, were under the age of 18 years, unable to provide informed consent, unable to complete the Delphi in English, or not based in Ireland (or in Europe for the developer cohort).

### Recruitment

Stakeholders were recruited through a combination of targeted invitations and open calls. Recruitment materials were shared with potential stakeholders via the research team’s professional networks and more widely on social media. A more detailed account is described in the study preregistration.

Potential stakeholders were asked to complete an online expression of interest outlining their stakeholder role and experience. Stakeholders were purposively selected to facilitate representation within and across stakeholder groups, to ensure a balanced mix of perspectives.

Recruitment materials were shared again before rounds 2 and 3 to increase numbers and to account for attrition.

### Analysis

**Round 1.** Open-text responses were analysed using qualitative content analysis to identify a list of items/priorities for inclusion in subsequent rounds.

**Round 2.** Item ratings were analysed in means, medians, standard deviations, minimums and maximums. Consensus thresholds were defined a priori. Items endorsed at a 6 or 7 on the scale, by at least 75% of stakeholders, were to be included in the final consensus set. Items endorsed at 6 or 7 by less than 50% of stakeholders were to be removed. Items falling between these thresholds were to be retained for re-rating in subsequent rounds. Consensus thresholds applied in this study are consistent with commonly used criteria in Delphi research (12).

**Round 3.** Item ratings were analysed in means, medians, standard deviations, minimums and maximums. Rankings were aggregated using the Borda Count Method, where the highest-ranked item received 10 points, the second-highest will receive 9 points, and so on, down to the 10th-ranked item received 1 point. Items not ranked received 0 points. The total Borda scores for each item were summed across all stakeholders to identify the top 10 priorities.

### Ethics

This study was approved by the Social Research Ethics Committee, University College Cork.

### Pre-registration

This study was pre-registered on OSF, where methodological details are available https://osf.io/6tkjh

## Results

### Demographics

A total of 28 participants took part in at least one round of the Delphi process. Participant characteristics for each round of the Delphi process are detailed in Tables 1-3, and a summary of participants’ stakeholder group and participation in each round is detailed in Table 4. Stakeholder groups were not mutually exclusive, as many participants identified with more than one stakeholder group. Figure 1 presents an overview of the three-round Delphi design.

**Table 1.**
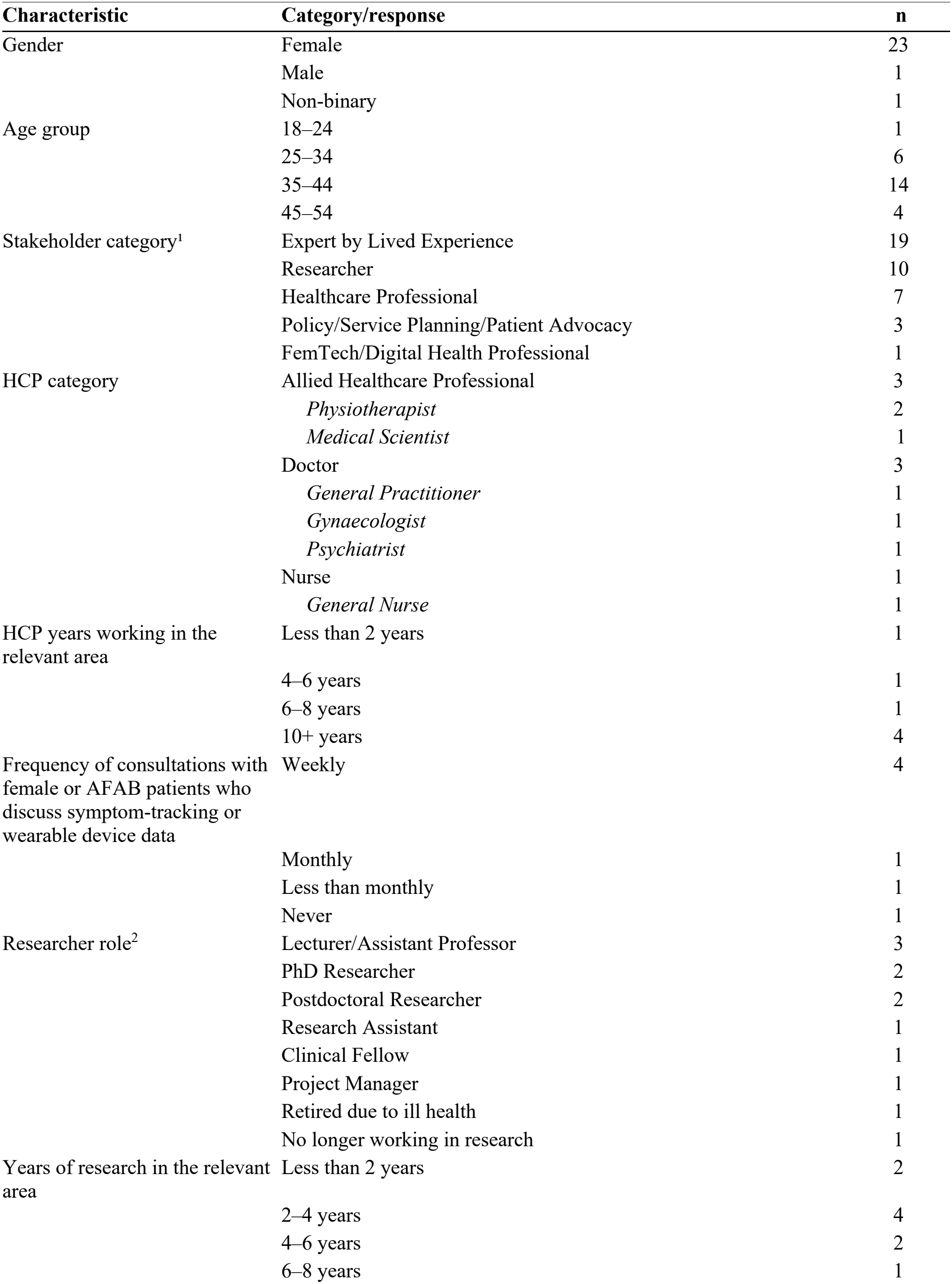
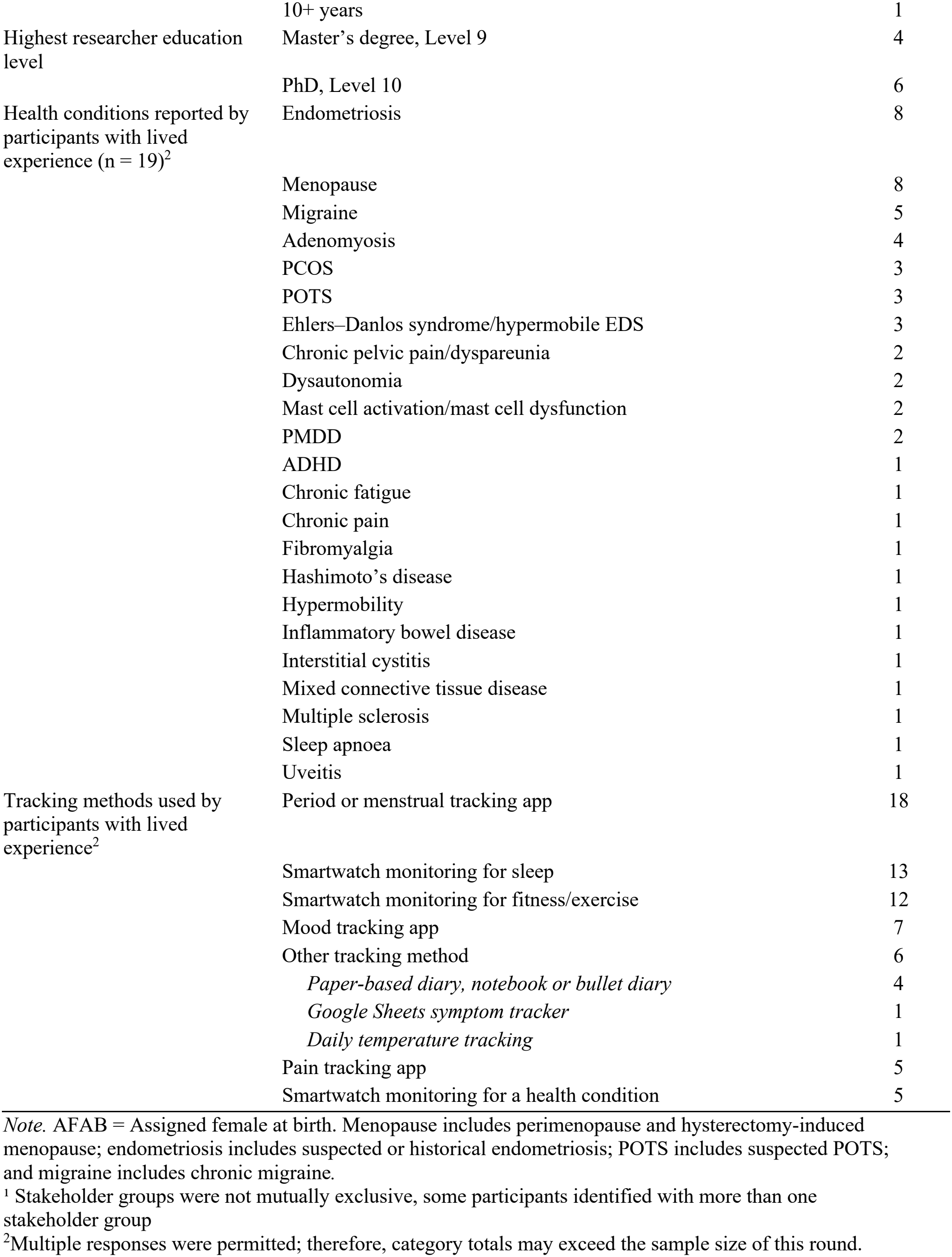
Round 1 Stakeholder Characteristics (n = 25)

| **Characteristic** | **Category/response** | **n** |
|---|---|---|
| Gender | Female | 23 |
|  | Male | 1 |
|  | Non-binary | 1 |
| Age group | 18–24 | 1 |
|  | 25–34 | 6 |
|  | 35–44 | 14 |
|  | 45–54 | 4 |
| Stakeholder category<sup>1</sup> | Expert by Lived Experience | 19 |
|  | Researcher | 10 |
|  | Healthcare Professional | 7 |
|  | Policy/Service Planning/Patient Advocacy | 3 |
|  | FemTech/Digital Health Professional | 1 |
| HCP category | Allied Healthcare Professional | 3 |
|  | *Physiotherapist* | 2 |
|  | *Medical Scientist* | 1 |
|  | Doctor | 3 |
|  | *General Practitioner* | 1 |
|  | *Gynaecologist* | 1 |
|  | *Psychiatrist* | 1 |
|  | Nurse | 1 |
|  | *General Nurse* | 1 |
| HCP years working in the relevant area | Less than 2 years | 1 |
|  | 4–6 years | 1 |
|  | 6–8 years | 1 |
|  | 10+ years | 4 |
| Frequency of consultations with female or AFAB patients who discuss symptom-tracking or wearable device data | Weekly | 4 |
|  | Monthly | 1 |
|  | Less than monthly | 1 |
|  | Never | 1 |
| Researcher role<sup>2</sup> | Lecturer/Assistant Professor | 3 |
|  | PhD Researcher | 2 |
|  | Postdoctoral Researcher | 2 |
|  | Research Assistant | 1 |
|  | Clinical Fellow | 1 |
|  | Project Manager | 1 |
|  | Retired due to ill health | 1 |
|  | No longer working in research | 1 |
| Years of research in the relevant area | Less than 2 years | 2 |
|  | 2–4 years | 4 |
|  | 4–6 years | 2 |
|  | 6–8 years | 1 |
|  | 10+ years | 1 |
| Highest researcher education level | Master’s degree, Level 9 | 4 |
|  | PhD, Level 10 | 6 |
| Health conditions reported by participants with lived experience (n = 19)<sup>2</sup> | Endometriosis | 8 |
|  | Menopause | 8 |
|  | Migraine | 5 |
|  | Adenomyosis | 4 |
|  | PCOS | 3 |
|  | POTS | 3 |
|  | Ehlers–Danlos syndrome/hypermobile EDS | 3 |
|  | Chronic pelvic pain/dyspareunia | 2 |
|  | Dysautonomia | 2 |
|  | Mast cell activation/mast cell dysfunction | 2 |
|  | PMDD | 2 |
|  | ADHD | 1 |
|  | Chronic fatigue | 1 |
|  | Chronic pain | 1 |
|  | Fibromyalgia | 1 |
|  | Hashimoto’s disease | 1 |
|  | Hypermobility | 1 |
|  | Inflammatory bowel disease | 1 |
|  | Interstitial cystitis | 1 |
|  | Mixed connective tissue disease | 1 |
|  | Multiple sclerosis | 1 |
|  | Sleep apnoea | 1 |
|  | Uveitis | 1 |
| Tracking methods used by participants with lived experience<sup>2</sup> | Period or menstrual tracking app | 18 |
|  | Smartwatch monitoring for sleep | 13 |
|  | Smartwatch monitoring for fitness/exercise | 12 |
|  | Mood tracking app | 7 |
|  | Other tracking method | 6 |
|  | *Paper-based diary, notebook or bullet diary* | 4 |
|  | *Google Sheets symptom tracker* | 1 |
|  | *Daily temperature tracking* | 1 |
|  | Pain tracking app | 5 |
|  | Smartwatch monitoring for a health condition | 5 |

*Note.* AFAB = Assigned female at birth. Menopause includes perimenopause and hysterectomy-induced menopause; endometriosis includes suspected or historical endometriosis; POTS includes suspected POTS; and migraine includes chronic migraine.
<sup>1</sup> Stakeholder groups were not mutually exclusive, some participants identified with more than one stakeholder group
<sup>2</sup>Multiple responses were permitted; therefore, category totals may exceed the sample size of this round.

**Table 2.** Round 2 Stakeholder Characteristics (n = 24)

| **Characteristic** | **Category/response** | **n** |
|---|---|---|
| Gender | Female | 23 |
|  | Male | 1 |
| Age group | 18–24 | 1 |
|  | 25–34 | 7 |
|  | 35–44 | 10 |
|  | 45–54 | 5 |
|  | 55–64 | 1 |
| Stakeholder category<sup>1</sup> | Expert by Lived Experience | 19 |
|  | Researcher | 9 |
|  | Healthcare Professional | 8 |
|  | Policy/Service Planning/Patient Advocacy | 3 |
|  | FemTech/Digital Health Professional | 2 |
| HCP category | Allied Healthcare Professional | 5 |
|  | *Physiotherapist* | 3 |
|  | *Dietitian* | 1 |
|  | *Medical Scientist* | 1 |
|  | Doctor | 2 |
|  | *General Practitioner* | 1 |
|  | *Psychiatrist* | 1 |
|  | Nurse | 1 |
|  | *General Nurse* | 1 |
| HCP years working in the relevant area | Less than 2 years | 1 |
|  | 2–4 years | 1 |
|  | 4–6 years | 1 |
|  | 10+ years | 5 |
| Frequency of consultations with female or AFAB patients who discuss symptom-tracking or wearable device data | Weekly | 5 |
|  | Less than monthly | 2 |
|  | Never | 1 |
| Researcher role<sup>2</sup> | Lecturer/Assistant Professor | 2 |
|  | PhD Researcher | 2 |
|  | Postdoctoral Researcher | 2 |
|  | Research Assistant | 1 |
|  | Centre Director | 1 |
|  | Clinical Fellow | 1 |
|  | Retired due to ill health | 1 |
|  | No longer working in research | 1 |
| Years of research in the relevant area | Less than 2 years | 1 |
|  | 2–4 years | 4 |
|  | 4–6 years | 2 |
|  | 10+ years | 2 |
| Highest researcher education level | Master’s degree, Level 9 | 3 |
|  | PhD, Level 10 | 6 |
| Health conditions reported by participants with lived experience<sup>2</sup> | Endometriosis | 9 |
|  | Menopause | 8 |
|  | Adenomyosis | 5 |
|  | Migraine | 4 |
|  | PCOS | 3 |
|  | POTS | 3 |
|  | Ehlers–Danlos syndrome/hypermobile EDS | 3 |
|  | Chronic pelvic pain/dyspareunia | 2 |
|  | Dysautonomia | 2 |
|  | ADHD | 1 |
|  | Chronic fatigue | 1 |
|  | Chronic pain | 1 |
|  | Fibromyalgia | 1 |
|  | Hashimoto’s disease | 1 |
|  | Hypermobility | 1 |
|  | Inflammatory bowel disease | 1 |
|  | Interstitial cystitis | 1 |
|  | Mast cell activation/mast cell dysfunction | 1 |
|  | Mixed connective tissue disease | 1 |
|  | Multiple sclerosis | 1 |
|  | PMDD | 1 |
|  | Uveitis | 1 |
| Tracking methods used by participants with lived experience<sup>2</sup> | Period or menstrual tracking app | 17 |
|  | Smartwatch monitoring for fitness/exercise | 14 |
|  | Smartwatch monitoring for sleep | 13 |
|  | Mood tracking app | 6 |
|  | Other tracking method | 6 |
|  | *Paper-based diary, notebook or bullet diary* | 4 |
|  | *Google Sheets symptom tracker* | 1 |
|  | *Daily temperature tracking* | 1 |
|  | Smartwatch monitoring for a health condition | 5 |
|  | Pain tracking app | 4 |

*Note.* AFAB = Assigned female at birth. Menopause includes perimenopause and hysterectomy-induced menopause; endometriosis includes suspected or historical endometriosis; POTS includes suspected POTS; and migraine includes chronic migraine*.*
<sup>1</sup> Stakeholder groups were not mutually exclusive, some participants identified with more than one stakeholder group
<sup>2</sup>Multiple responses were permitted; therefore, category totals may exceed the sample size of this round.

**Table 3.**
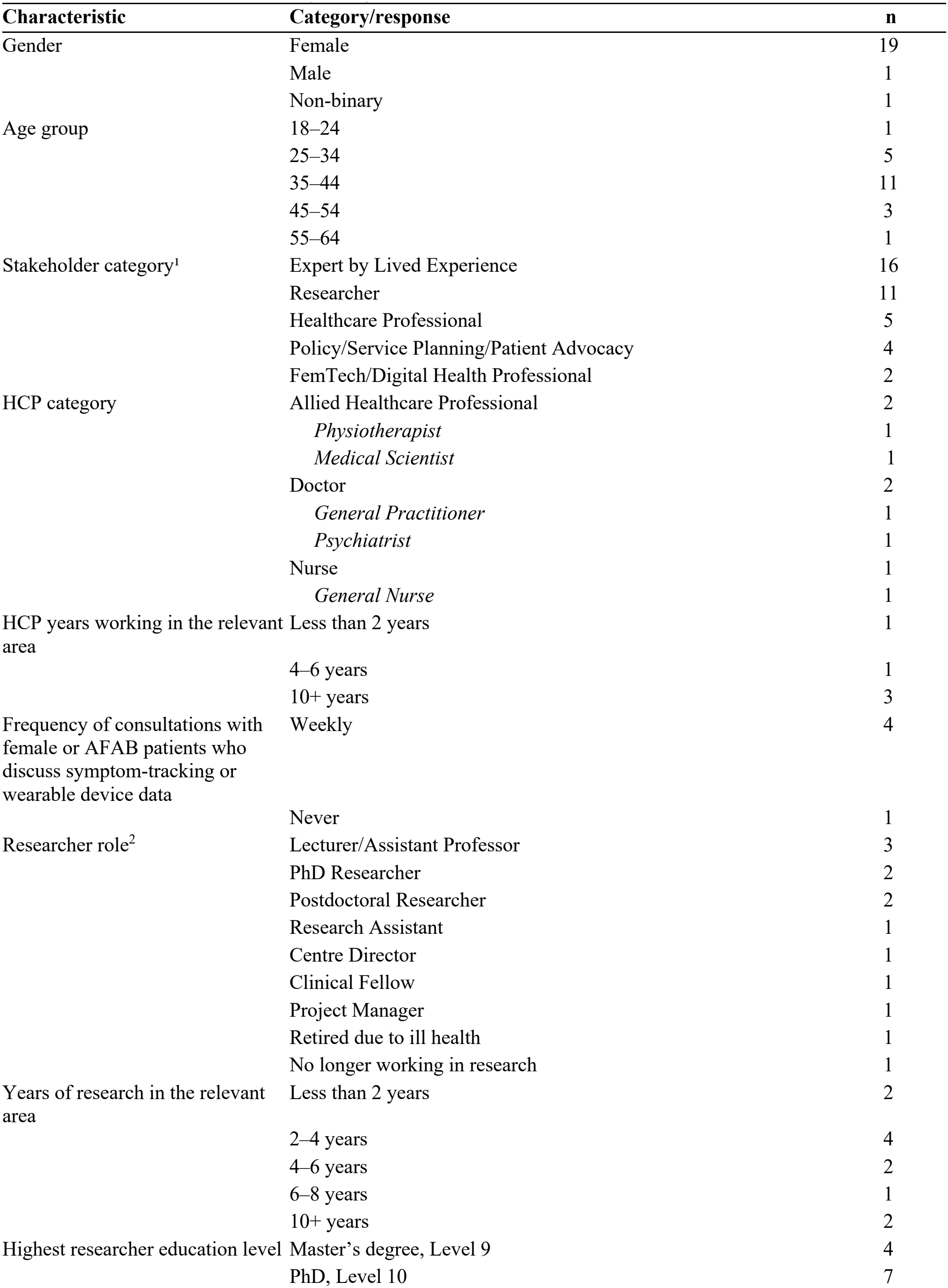
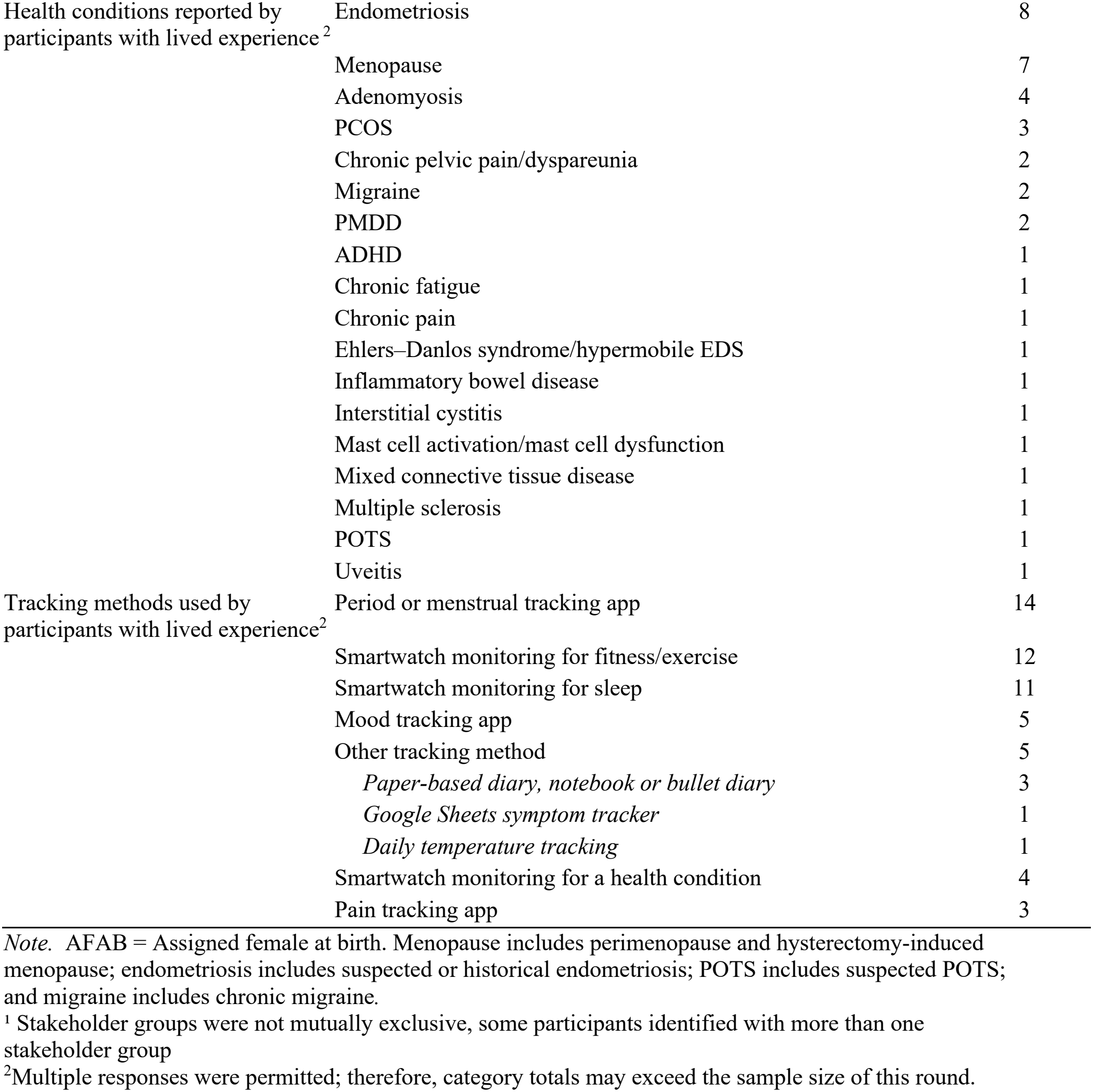
Round 3 Stakeholder Characteristics (n = 21)

**Table 4.**
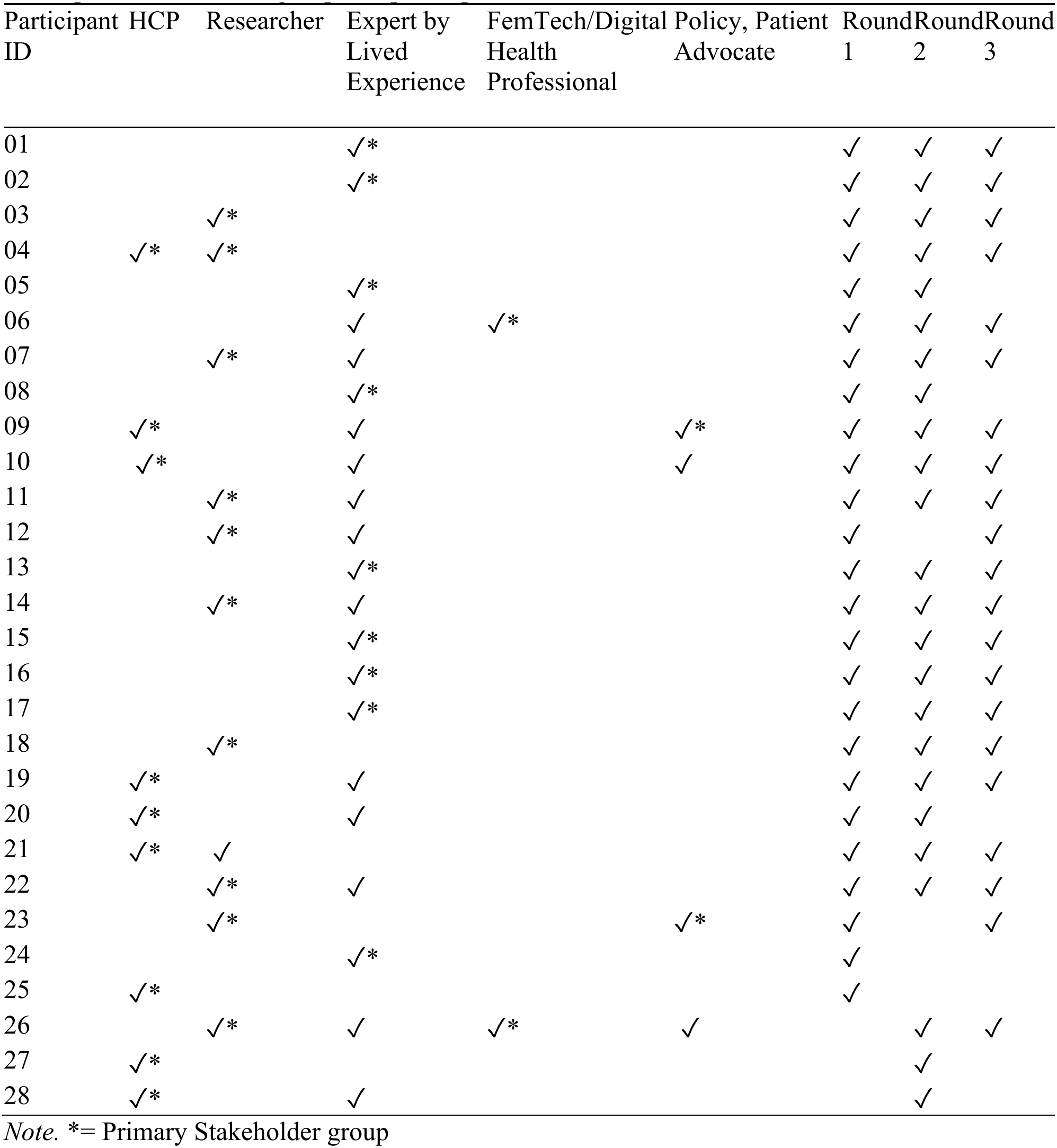
Participants’ stakeholder group and participation in each round.

### Delphi Round 1

Qualitative content analysis of stakeholders round 1 responses identified 22 priorities for integrating FemTech and PGHD into women’s healthcare in Ireland. The list of priorities is provided in Table 5.

**Table 5.**
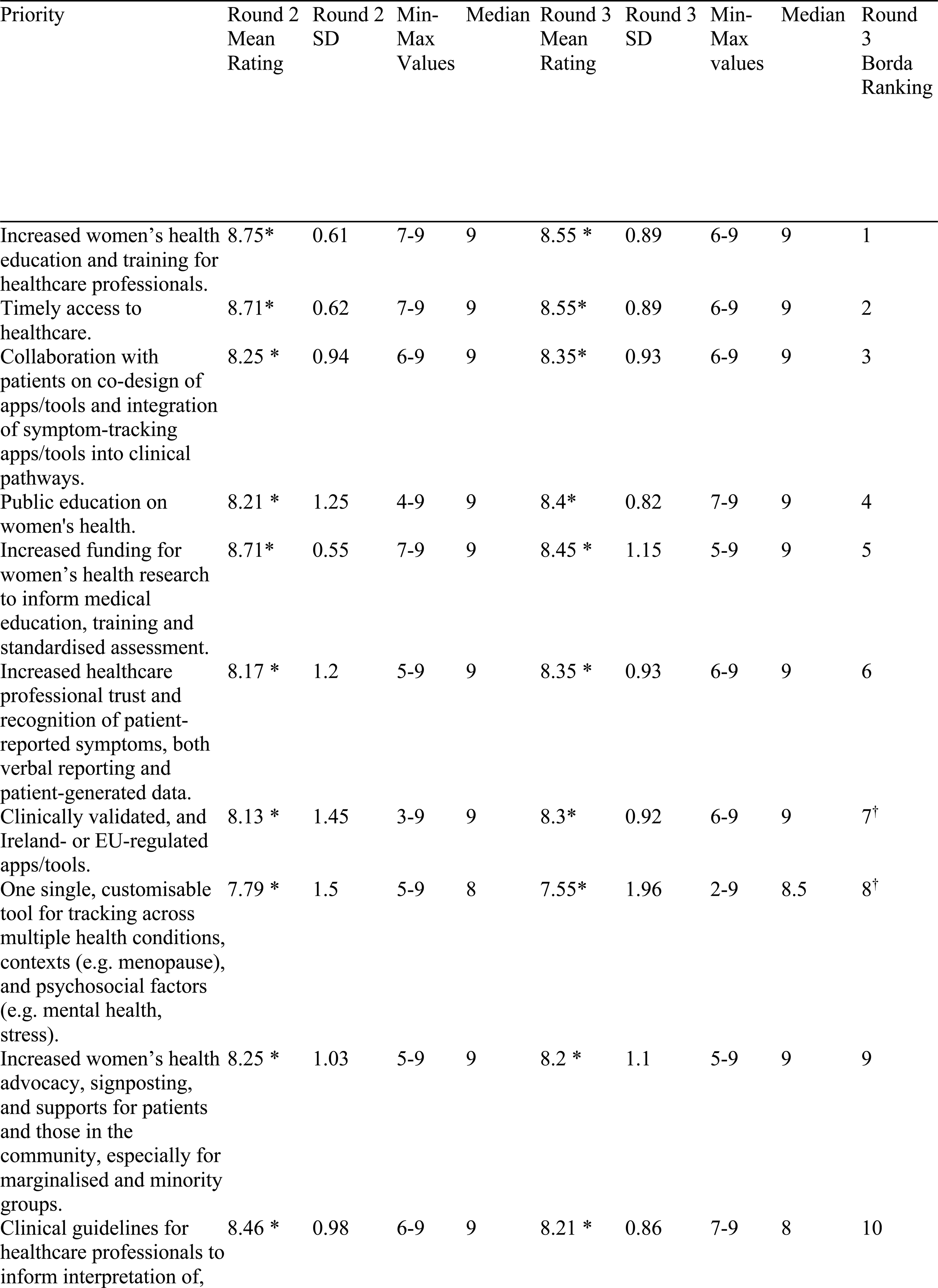
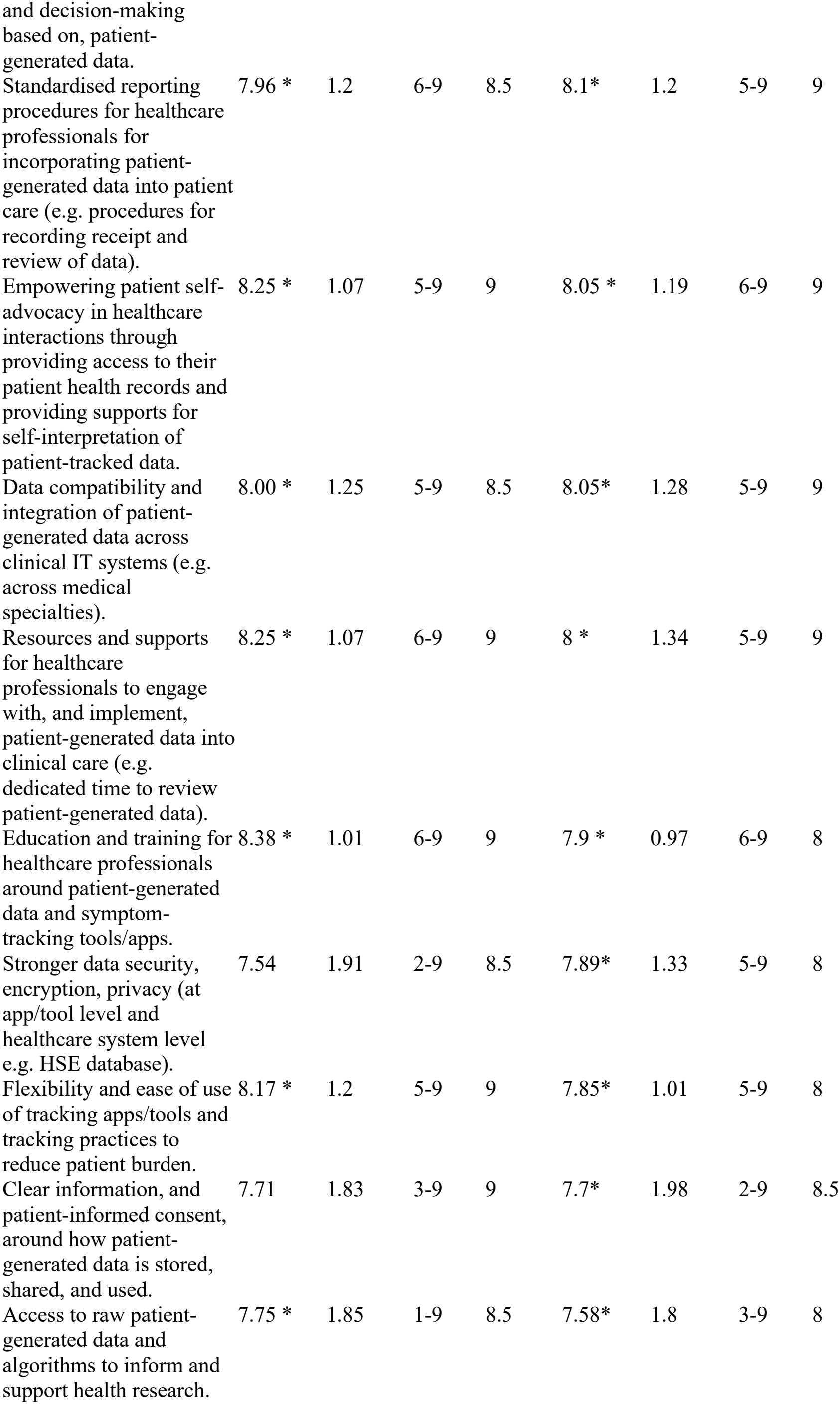
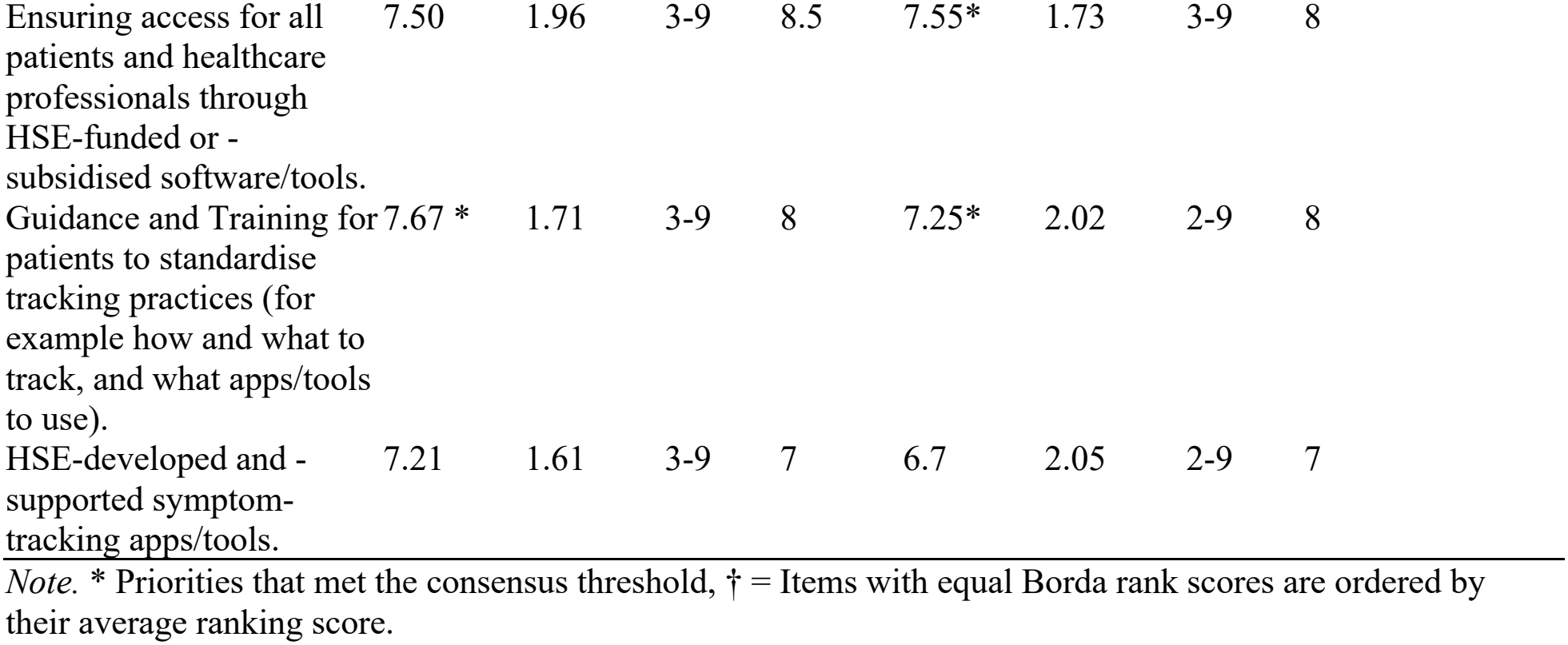
Ratings, SD, Min –Max values and Median of priorities at round 2 and ratings, SD, Min – Max values, Median and Borda Ranking at round 3.

| Priority | Round 2 Mean Rating | Round 2 SD | Min-Max Values | Median | Round 3 Mean Rating | Round 3 SD | Min-Max values | Median | Round 3 Borda Ranking |
|---|---|---|---|---|---|---|---|---|---|
| Increased women’s health education and training for healthcare professionals. | 8.75* | 0.61 | 7-9 | 9 | 8.55 * | 0.89 | 6-9 | 9 | 1 |
| Timely access to healthcare. | 8.71* | 0.62 | 7-9 | 9 | 8.55* | 0.89 | 6-9 | 9 | 2 |
| Collaboration with patients on co-design of apps/tools and integration of symptom-tracking apps/tools into clinical pathways. | 8.25 * | 0.94 | 6-9 | 9 | 8.35* | 0.93 | 6-9 | 9 | 3 |
| Public education on women's health. | 8.21 * | 1.25 | 4-9 | 9 | 8.4* | 0.82 | 7-9 | 9 | 4 |
| Increased funding for women’s health research to inform medical education, training and standardised assessment. | 8.71* | 0.55 | 7-9 | 9 | 8.45 * | 1.15 | 5-9 | 9 | 5 |
| Increased healthcare professional trust and recognition of patient-reported symptoms, both verbal reporting and patient-generated data. | 8.17 * | 1.2 | 5-9 | 9 | 8.35 * | 0.93 | 6-9 | 9 | 6 |
| Clinically validated, and Ireland- or EU-regulated apps/tools. | 8.13 * | 1.45 | 3-9 | 9 | 8.3* | 0.92 | 6-9 | 9 | 7<sup>†</sup> |
| One single, customisable tool for tracking across multiple health conditions, contexts (e.g. menopause), and psychosocial factors (e.g. mental health, stress). | 7.79 * | 1.5 | 5-9 | 8 | 7.55* | 1.96 | 2-9 | 8.5 | 8<sup>†</sup> |
| Increased women’s health advocacy, signposting, and supports for patients and those in the community, especially for marginalised and minority groups. | 8.25 * | 1.03 | 5-9 | 9 | 8.2 * | 1.1 | 5-9 | 9 | 9 |
| Clinical guidelines for healthcare professionals to inform interpretation of, and decision-making based on, patient-generated data. | 8.46 * | 0.98 | 6-9 | 9 | 8.21 * | 0.86 | 7-9 | 8 | 10 |
| Standardised reporting procedures for healthcare professionals for incorporating patient-generated data into patient care (e.g. procedures for recording receipt and review of data). | 7.96 * | 1.2 | 6-9 | 8.5 | 8.1* | 1.2 | 5-9 | 9 |  |
| Empowering patient self-advocacy in healthcare interactions through providing access to their patient health records and providing supports for self-interpretation of patient-tracked data. | 8.25 * | 1.07 | 5-9 | 9 | 8.05 * | 1.19 | 6-9 | 9 |  |
| Data compatibility and integration of patient-generated data across clinical IT systems (e.g. across medical specialties). | 8.00 * | 1.25 | 5-9 | 8.5 | 8.05* | 1.28 | 5-9 | 9 |  |
| Resources and supports for healthcare professionals to engage with, and implement, patient-generated data into clinical care (e.g. dedicated time to review patient-generated data). | 8.25 * | 1.07 | 6-9 | 9 | 8 * | 1.34 | 5-9 | 9 |  |
| Education and training for healthcare professionals around patient-generated data and symptom-tracking tools/apps. | 8.38 * | 1.01 | 6-9 | 9 | 7.9 * | 0.97 | 6-9 | 8 |  |
| Stronger data security, encryption, privacy (at app/tool level and healthcare system level e.g. HSE database). | 7.54 | 1.91 | 2-9 | 8.5 | 7.89* | 1.33 | 5-9 | 8 |  |
| Flexibility and ease of use of tracking apps/tools and tracking practices to reduce patient burden. | 8.17 * | 1.2 | 5-9 | 9 | 7.85* | 1.01 | 5-9 | 8 |  |
| Clear information, and patient-informed consent, around how patient-generated data is stored, shared, and used. | 7.71 | 1.83 | 3-9 | 9 | 7.7* | 1.98 | 2-9 | 8.5 |  |
| Access to raw patient-generated data and algorithms to inform and support health research. | 7.75 * | 1.85 | 1-9 | 8.5 | 7.58* | 1.8 | 3-9 | 8 |  |
| Ensuring access for all patients and healthcare professionals through HSE-funded or -subsidised software/tools. | 7.50 | 1.96 | 3-9 | 8.5 | 7.55* | 1.73 | 3-9 | 8 |  |
| Guidance and Training for patients to standardise tracking practices (for example how and what to track, and what apps/tools to use). | 7.67 * | 1.71 | 3-9 | 8 | 7.25* | 2.02 | 2-9 | 8 |  |
| HSE-developed and -supported symptom-tracking apps/tools. | 7.21 | 1.61 | 3-9 | 7 | 6.7 | 2.05 | 2-9 | 7 |  |

*Note.* \* Priorities that met the consensus threshold, † = Items with equal Borda rank scores are ordered by their average ranking score.

### Delphi Round 2

In Delphi round 2, 18 priorities were endorsed by stakeholders according to the a priori consensus thresholds. Four priorities were endorsed at 6 or 7 by between 50% and 75% of the stakeholders, and were thus carried across to round 3 for re-rating. Mean, median, and standard deviations, and minimum and maximum ratings of the items rated in round 2 are presented in Table 5.

### Delphi Round 3

In Delphi round 3, three of the four priorities carried over for re-rating were endorsed by stakeholders according to the consensus thresholds. In total, twenty-one of the twenty-two priorities identified in round 1 were endorsed by round 3. Borda ranking identified the top ten priorities. Mean, median, and standard deviations, and minimum and maximum ratings of all items, and Borda ranking positions of the top ten items in round 3 are presented in Table 5.

## Discussion

### Findings and Interpretation

The top ten stakeholder-ranked priorities, presented in Table 5, underscore four key areas for action: 1. increased HCP education, training, and clinical guidelines; 2. timely access to care, women’s health education, and increased supports for patients/the public; 3. FemTech which is co-designed with patients, clinically validated, and is comprehensive and customisable; 4. increased funding for women’s health research.

Across the priorities ranked by stakeholders, a central finding was that successful and meaningful integration of PGHD into clinical care in Ireland depends on strengthening the foundations of high-quality, patient-centred women’s healthcare. These priorities included improving HCP’s education and training on women’s health, ensuring timely access to healthcare, ensuring that patients’ symptoms and experiences are trusted and recognised, and increased research into women’s health. Stakeholders also prioritised the need for FemTech to be comprehensive, accurate, clinically validated and regulated, and to align with patients’ needs, in order for it to guide clinical decision-making, and be integrated into clinical pathways.

### Results in the Context of What is Known

Stakeholders prioritised the need for increased funding for women’s health research, which could lay a stronger foundation for HCP education and training on women’s health, and increased HCP trust and recognition of patient-reported symptoms. These priorities reflect the current context of women health. Women spend 25% more of their lifetime in poor health compared to men, yet women’s health remains underfunded, particularly in relation to health conditions that disproportionately affect women (13–16). Historical gaps in basic science research and sex-disaggregated analyses have limited understanding of women’s health, presenting implications for sex- and gender-appropriate and evidence-based clinical guidelines (16–20). Diagnostic delays and misdiagnosis are common across women’s health, and while a range of factors including research and medical training gaps can contribute, there are frequent reports of symptom minimisation, dismissal, and the psychologising of symptoms, raising broader concerns about the credibility afforded to women’s accounts of their own health e.g. (e.g. 21, 22–25). Combined, these gaps in research and clinical evidence, alongside challenges surrounding diagnosis and the recognition of women’s symptoms in clinical encounters, present significant challenges for women’s healthcare, underscoring the importance of the stakeholder-ranked priorities for addressing these systemic issues.

Stakeholder priorities also included the need for clinically validated tools, and clinical guidelines to inform HCP interpretation and decision-making with PGHD. These priorities are in line with previous research exploring HCPs’ attitudes and perspectives on PGHD. While HCPs widely recognise the value of PGHD for monitoring and understanding health and disease, concerns have been raised around data quality and validity relating not only to the technologies themselves but also in relation to patient-use (4). Similarly, HCPs have identified data trustworthiness and standardised tools as enablers to the integration of PGHD (9). HCPs have a preference for PGHD access through their existing electronic health record systems, and are cognisant of the need for HCP training to improve digital literacy and data interpretation (4). While Pakianathan et al. (9) identified some HCP concerns about patients’ “selective disclosure” of data, or non-compliance with tracking, stakeholders participating in the Delphi study identified the need for greater trust in patients self-reported symptoms. Existing research has demonstrated that women also value digital health tools which accurately collect data, as well as which are customisable, and which provide evidence-based health information (2), which was also reflected in the priorities identified by this study’s stakeholders. The stakeholder-identified priorities of public education on women health, and increased supports for patients, have the potential to support patient use of these technologies, supporting the meaningful collection and use of PGHD.

### Clinical Implications

The prioritisation of timely access to healthcare highlights that although FemTech may support clinical care, its clinical value is limited if patients cannot access timely and appropriate healthcare. This is particularly relevant in Ireland where healthcare workforce shortages, lengthy waiting lists, and inequalities in healthcare access present significant challenges for patients (26). Addressing these system-level barriers is essential to ensuring that any potential benefits of FemTech and PGHD can be realised in clinical practice.

The priorities identified in this study are particularly timely given Ireland’s “Digital for Care: A Digital Health Framework for Ireland 2024-2030” which outlines plans for a more digitised and connected healthcare system, including electronic health records, greater patient involvement in their care, and fostering an environment that supports digital health innovation, and which is informed by EU digital health policy objectives (10). However, Ireland currently lags behind some of its European counterparts in its use of health data, including incomplete and inconsistent use of electronic health records (27). The findings of this study may also have relevance beyond Ireland, particularly in the context of European initiatives which seek to improve health data access, interoperability, and develop digital infrastructures across health care systems (9). These initiatives, including the European Health Data Space and the UK’s Personalised Health and Care 2020 Framework, can provide a grounding for the uptake of digital health technologies and integrated of PGHD into clinical care (9, 28, 29). However realising their potential will depend on addressing the priorities identified in this study. Doing so has the potential to support the integration of FemTech and PGHD across a wide range of women’s healthcare, across menstrual, reproductive, and perinatal health, such as dysmenorrhea, premenstrual dysphoric disorder, maternal and foetal monitoring, gestational diabetes, and beyond (30–34).

### Research Implications

The research implications of this study’s findings are wide-ranging. Increased women’s health research is essential to advance understanding not only of women’s reproductive health but also of conditions unique to or disproportionately affecting women, those influenced by hormonal fluctuations, and conditions which present differently in women. In relation to FemTech specifically, this foundational research into women’s health would inform the development of more evidence-based FemTech that better reflects the diversity of women’s health and experiences. Such evidence-based technologies, which are clinically validated and regulated, could support HCPs and healthcare systems confidence in the accuracy and clinical utility of these technologies (4).

Increased women’s health research would more broadly inform medical education and training, alongside continued efforts to identify and address existing gaps in women’s health in medical education, as well as support clinical decision-making and guidelines (13, 16). This could also provide a stronger evidence base to support public education on women’s health, alongside research which can identify gaps in public health knowledge and awareness, as well as advocacy and supports for patients. Further research is needed to explore patient-HCP communication, particularly how and where HCP trust in patient-reported symptoms breaks down, as reflected in patient experiences of symptom invalidation and “medical gaslighting” e.g. (7, 24, 35), and how this trust can be fostered so that women’s perspectives on their health can be meaningfully incorporated into clinical decision-making. Further research employing co-design approaches should explore women’s priorities for FemTech design, including the potential for a single app or digital ecosystem which supports the tracking of all relevant health metrics, as well as how women would like these technologies integrated into clinical care (36). This approach could help ensure that the development of future FemTech reflects women’s needs and preferences.

### Strengths and Limitations

To our knowledge, this is the first study to identify and rank stakeholder priorities for how FemTech and PGHD can be incorporated into clinical care. While existing research has identified potential challenges to integration, a key strength of this Delphi study is its use of expert stakeholder consensus to rank these challenges, helping to establish which priorities are considered of most importance, informing future directions for research, FemTech development, and policy to support the integration of FemTech and PGHD into clinical care.

This study explored priorities for incorporating FemTech into clinical care in the Republic of Ireland. While many of the identified priorities may be of relevance to countries with comparable levels of economic development and similar healthcare system structures, their transferability to other settings may be limited. For example, countries with fragmented or unequal access to healthcare, and systems with poor digital infrastructure may require the prioritisation of different factors (36). Similarly, underrepresentation of diverse populations in health datasets can result in algorithmic bias, and cultural attitudes and stigma surrounding menstrual, sexual, and women’s health more broadly may give rise to different challenges and priorities for FemTech use and integration (36, 37).

Despite extensive recruitment efforts, HCPs, particularly doctors, and FemTech/digital health professionals were underrepresented in the study sample. This may have limited the range of clinical and technical perspectives influencing the priorities identified, rated, and ranked. Furthermore, the inclusion criteria for experts by lived experience to have experience using FemTech may have limited perspectives of individuals experiencing barriers to accessing or engaging with digital health technologies.

### Conclusions

This Delphi study contributes to an emerging field in which the potential of FemTech and PGHD to support women’s healthcare remains largely unrealised, by establishing expert stakeholder priorities for addressing challenges to the integration of FemTech and PGHD into clinical care in the Republic of Ireland. In order to realise the potential of FemTech and PGHD in women’s health, first several essential conditions must be put in place: high-quality, accessible, patient-centred healthcare; clinically validated and regulated FemTech which works for patients and HCPs; increased funding for women’s health research; increased supports for women’s health education, advocacy and supports for the public; and clinical guidelines for HCPs on PGHD use in clinical care. These findings may inform the prioritisation of future research, FemTech development, and policy with the potential for supporting PGHD integration into women’s healthcare in the future.

## Acknowledgements

This research was funded by Lero, The Research Ireland Centre for Software (SFI 13/RC/2094_P2), and a Health Research Board Conference and Events Grant (CES-2025-047). The funders had no role in the design, conduct, analysis, interpretation or manuscript preparation of this research.

We would like to thank our Public and Patient Involvement (PPI) panel members for their valuable contributions and insights.

We would also like to thank all stakeholders who took part in the Delphi study, and who attended and contributed to the Exploring FemTech in Healthcare: Women’s Experiences and Stakeholder Priorities webinar. Their expertise, experiences, and perspectives were valuable in informing the consensus process.

## FemTech in Clinical Care Delphi Group Members

The following members of the Delphi stakeholder group have agreed to be acknowledged by name for their contributions to the consensus process: Dr Yvonne Hartnett, Ayisha Lightbourne, Dr Brenda Moran, Dr Tanya M Mulcahy, Dr Camille Nadal, Orla O’Connor, Dr Danielly de Paula, Dr Amanda Tivnan, Samanatha Trevaskis

## CRediTAuthorship

**Jennifer Cooney-Quane:** Conceptualisation, Methodology, Formal Analysis, Investigation, Resources, Data Curation, Project Administration, Supervision, Funding Acquisition, Visualisation, Writing – Original Draft, Writing – Review and Editing. **Debra Daly:** Conceptualisation,, Investigation, Formal Analysis, Data Curation, Visualisation, Writing – Review and Editing. **Sarah Foley:** Conceptualisation, Investigation, Methodology, Project Administration, Supervision, Funding Acquisition, Writing – Review and Editing.

## Declaration of generative AI use

The authors report generative AI was not used in their research or preparation of this manuscript.

## Disclosure of interest

The authors report there are no competing interests to declare

## Data Availability Statement

The participants of this study did not give written consent for their data to be shared publicly. To protect participant confidentiality, the supporting data are not publicly available.

## Footnotes

a A note on terminology. In this paper we broadly use the term “women’s health” to refer to female reproductive health, including menstruation, menopause, pregnancy, as well as health conditions that disproportionately affect women, which may be influenced by the menstrual cycle, and which may present differently in women. We recognise that “women’s health” is not exclusive to those who were assigned female at birth and who identify as female, and also includes transgender men and women, and non-binary individuals. We also acknowledge that both sex and gender can shape health and healthcare experiences.

## Notes

### Competing Interest Statement

The authors have declared no competing interest.

### Clinical Protocols

https://osf.io/6tkjh

### Author Declarations

Social Research Ethics Committee of University College Cork gave ethical approval for this work

